# Brain age prediction in neurodegenerative disorders via autoencoder architectures

**DOI:** 10.64898/2026.12.14.26370482

**Authors:** Aakanksha Singh, Jay Bhatt, Justin Rozeboom, Ethan Tu, Karteek Popuri, Mirza Faisal Beg, the Canadian ALS Neuroimaging Consortium (CALSNIC), Sanjay Kalra, Nilanjan Ray, Dana Cobzas, the Alzheimer’s Disease Neuroimaging Initiative

## Abstract

As global populations age and the prevalence of neurodegenerative diseases increases, neuroimaging biomarkers that capture deviations from normal brain aging are increasingly needed. Brain age prediction from non-invasive structural magnetic resonance imaging (MRI) yields the predicted age difference (PAD). PAD serves as an index of how much older or younger a brain appears relative to chronological age. Here, we propose a dual-task ResNet-style autoencoder that learns latent representations of brain structure for age estimation, with accuracy approaching that of a state-of-the-art benchmark (SFCN-reg) when trained and evaluated on the same data. Using this model, we evaluated the PAD biomarker on 429 scans from 428 participants across Alzheimer’s Disease (AD), Amyotrophic Lateral Sclerosis (ALS), and healthy control (HC) groups. All statistical analyses were adjusted for age and sex, and regional volumes additionally for intracranial volume. PAD was substantially elevated in AD (mean PAD = 6.49 years; Cohen’s *d* = 1.27) but not significantly elevated in ALS (mean PAD = 1.56 years; *d* = 0.19). In AD, higher PAD was associated with ventricular enlargement, widespread cortical thinning, most strongly in temporoparietal association cortex, and poorer performance on all clinical measures. In contrast, PAD in ALS was associated with lower hippocampal, thalamic, striatal, and corpus callosum volumes and with ventricular enlargement, but not with motor cortex thickness. In ALS, PAD was also weakly associated with cognitive screening scores (ECAS) but not with symptom duration, functional status, or progression rate. Grad-CAM maps showed similar, aging-related attention patterns in both disease groups. These findings suggest that brain age is most sensitive to diseases whose pathology overlaps with normal aging, as in AD, and that in ALS it primarily reflects subcortical and extra-motor involvement rather than focal motor cortex degeneration. PAD may therefore be more useful for characterizing disease extent and stratifying patients than for diagnosis.

## Introduction

There is a demographic shift caused by population growth and increased lifespan, putting more people in an older age range where many disabling neurodegenerative diseases are more prevalent [1]. With this increase in an aging population, it is crucial for healthcare systems to understand the connection between disease mechanisms and brain aging processes [2]. Even healthy aging is associated with functional decline and changes in brain structure which are identifiable via neuroimaging [3].

Brain age prediction has emerged as a quantitative index for measuring the neuroanatomical health of the brain relative to normal aging trajectories [2]. Normative models of healthy brains across a wide age range can form a basis for measuring abnormal apparent brain age of new samples due to their deviation from the healthy model. The metric used to describe the deviation from the healthy brain age model is the Predicted Age Difference (PAD), where a positive value indicates that an individual’s brain appears older than their chronological age, and a negative value indicates that it appears younger [4]. PAD has been repeatedly validated as a meaningful biomarker for a diverse range of neurological diseases such as schizophrenia, multiple sclerosis, and dementia [5, 6] and positively correlates with mortality risk [7].

Brain age prediction methods have evolved considerably. Early approaches applied kernel regression methods to image-derived features such as grey and white matter maps and regional volume and thickness measures [8, 9], and already identified elevated PAD in mild Alzheimer’s Disease (AD) [8]. However, they relied on manual feature engineering. Deep learning removed this requirement by learning representations directly from high-dimensional imaging data [10], and 3D convolutional neural networks trained end-to-end on raw magnetic resonance imaging (MRI) data were shown to outperform Gaussian process regression while producing a reliable and heritable brain age biomarker [11]. With large repositories such as the UK Biobank [12], architectures such as the Simple Fully Convolutional Network (SFCN), which won the 2019 Predictive Analysis Challenge [13], and ResNet-based models [14] achieved high accuracy. Because complex models risk overfitting to site-specific noise, transfer learning from large multi-site datasets [5, 14] and the inclusion of variables such as sex, scanner type, or image quality [6, 14] have been used to improve generalization. More recent work has explored transformer-based and self-supervised approaches [15], contrastive learning for robustness across sites [16], voxel-wise brain age estimation with encoder–decoder architectures [17] and multitask autoencoders that combine age prediction with image reconstruction and other auxiliary tasks [18]. Nonetheless, the comparatively simple SFCN architecture remains a strong baseline and has outperformed more complex transformer-based models on external cohorts [19].

Brain age may be particularly informative when comparing neurodegenerative diseases that differ in how closely their pathology overlaps with normal aging, such as Alzheimer’s Disease (AD) and Amyotrophic Lateral Sclerosis (ALS). In AD, atrophy preferentially affects medial temporal and higher-order association cortex [20], and a largely association-cortex network that matures late in development and degenerates faster in old age mirrors the pattern of brain abnormalities seen in AD [21]. Elevated brain age in AD is well documented [4, 6]. In contrast, fewer studies have looked at PAD in relation to ALS. ALS is a fatal neurodegenerative disease defined by the degeneration of both upper and lower motor neurons. However, ALS pathology is not confined to the motor system. pTDP-43 pathology appears to spread sequentially from the motor cortex to prefrontal cortex, striatum, and eventually the hippocampus [22], and more than half of patients show cognitive or behavioural impairment [23]. Cerebral involvement in ALS is therefore focal early in the disease and variable in extent between patients. Moreover, there is considerable diagnostic delay in ALS of 10–16 months during which substantial and irreversible neuronal loss occurs [24]. Quantitative neuroimaging biomarkers that capture the extent of cerebral involvement could help stratify patients, inform prognosis, and evaluate treatment response. Evidence on brain age in ALS, however, is limited and partly discrepant. In 112 patients, Hermann et al. [25] found no group-level increase in PAD, but elevated PAD in patients with cognitive or behavioural impairment and no effect of motor impairment, whereas a study of 170 patients with sporadic ALS reported a mean PAD of 1.77 years [26]. Both studies associated higher PAD with cognitive impairment and linked brain age to survival, and a small longitudinal study found that accelerated brain aging progressed over time and was associated with executive dysfunction [27]. Comparing AD and ALS allows us to examine how far a global, aging-derived biomarker captures disease-related changes when the pathology does and does not overlap with normal aging.

To predict brain age for this PAD biomarker, we propose a dual-task ResNet-style autoencoder architecture trained on T1-weighted (T1w) MRI data from a normative cohort of healthy controls (HC). This framework uses a standard image reconstruction task to learn a latent representation of anatomical structure from T1w MRI scans, which is designed to provide richer latent variables for a global brain age prediction regression task. Residual encoders were chosen for their ability to mitigate the vanishing gradient problem through identity mapping in deep networks [28]. Transformer vision models typically require large training datasets to perform well, whereas our convolutional model is capable of generalization from a smaller collection of data.

This framework achieves accuracy approaching that of a state-of-the-art model (SFCN-reg) when both are trained and evaluated on the same data. We then apply it to AD and ALS cohorts to 1) evaluate group differences in PAD, 2) identify associations between PAD and clinical measures, 3) examine associations between PAD and regional brain structure, and 4) use Grad-CAM to examine which regions drive the model’s age predictions. We show that PAD is substantially elevated in AD and tracks temporoparietal atrophy, ventricular enlargement, and clinical severity. Conversely, in ALS, it is not significantly elevated at the group level but is associated with subcortical and extra-motor structures rather than the motor cortex. These findings suggest that brain age is most sensitive to diseases whose pathology overlaps with normal aging.

## Materials and methods

### Data acquisition and processing

Structural T1w MRI data were obtained from the Alzheimer’s Disease Neuroimaging Initiative (ADNI), the Canadian ALS Neuroimaging Consortium (CALSNIC), the Dallas Lifespan Brain Study (DLBS), and the Information eXtraction from Images (IXI) dataset [29–32]. CALSNIC comprises two multicentre cohorts (CALSNIC-1 and CALSNIC-2) acquired using a harmonized data collection protocol across sites, and data from both phases were included in this study.

Data used in the preparation of this article were obtained from the Alzheimer’s Disease Neuroimaging Initiative (ADNI) database (adni.loni.usc.edu). The ADNI was launched in 2003 as a public-private partnership, led by Principal Investigator Michael W. Weiner, MD. The primary goal of ADNI has been to test whether serial magnetic resonance imaging (MRI), positron emission tomography (PET), other biological markers, and clinical and neuropsychological assessment can be combined to measure the progression of mild cognitive impairment (MCI) and early Alzheimer’s disease (AD).

ADNI data were used to investigate AD-related effects on brain aging, and CALSNIC data were used to study ALS. IXI and DLBS, containing only healthy participants, served as additional normative lifespan datasets [31, 32]. Participants were excluded if a T1w MRI scan and associated demographic data (diagnosis, age, and sex) were not available (Table 1).

**Table 1.**
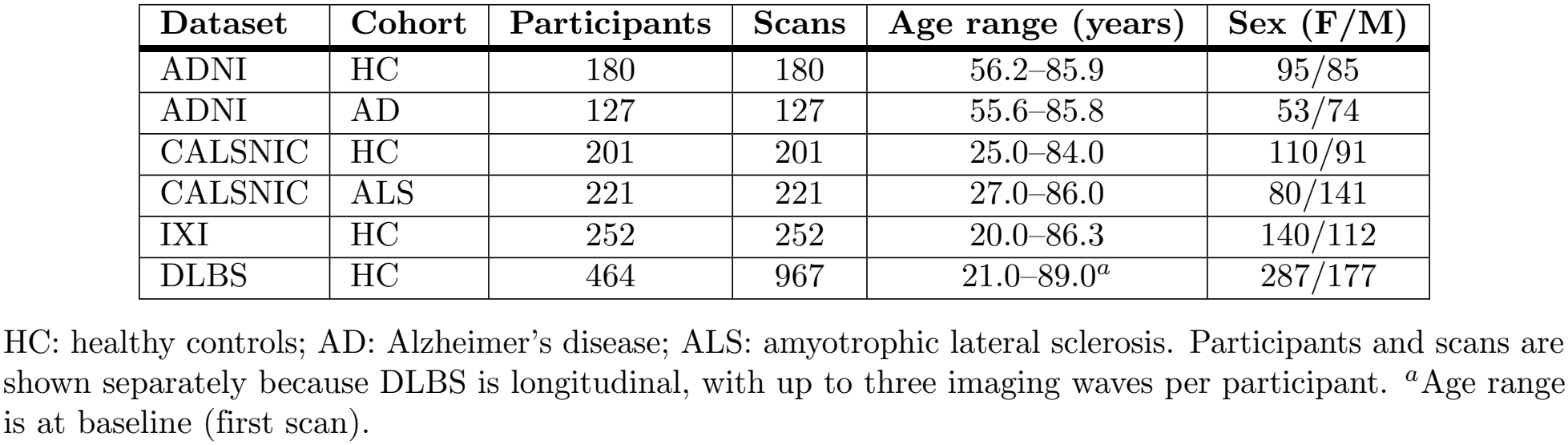
Participant demographics by dataset and cohort.

| **Dataset** | **Cohort** | **Participants** | **Scans** | **Age range (years)** | **Sex (F/M)** |
|---|---|---|---|---|---|
| ADNI | HC | 180 | 180 | 56.2–85.9 | 95/85 |
| ADNI | AD | 127 | 127 | 55.6–85.8 | 53/74 |
| CALSNIC | HC | 201 | 201 | 25.0–84.0 | 110/91 |
| CALSNIC | ALS | 221 | 221 | 27.0–86.0 | 80/141 |
| IXI | HC | 252 | 252 | 20.0–86.3 | 140/112 |
| DLBS | HC | 464 | 967 | 21.0–89.0<sup>*a*</sup> | 287/177 |

HC: healthy controls; AD: Alzheimer’s disease; ALS: amyotrophic lateral sclerosis. Participants and scans are shown separately because DLBS is longitudinal, with up to three imaging waves per participant. <sup>*a*</sup>Age range is at baseline (first scan).

Preprocessing followed the protocol outlined by Leonardsen et al. [5]. T1w scans were skull-stripped using FreeSurfer [33], rigidly registered to MNI152 space using FSL [34], and cropped to remove empty areas. Inputs were downsampled and center-cropped to 96 *×* 128 *×* 96 voxels for network input. Image intensities were clipped to the 0.5–99.5th percentile and scaled to a zero-one interval. Random augmentation was applied during training only.

### Ethics statement

All CALSNIC study participants provided written informed consent and the study was authorized by the local research ethics review board at each site in accordance with the ethical standards laid down in the 1964 Declaration of Helsinki and its later amendments. CALSNIC is registered with ClinicalTrials.gov as NCT02405182 and NCT03362658 on April 1, 2015, and December 5, 2017, respectively. ADNI, IXI, and DLBS are publicly available datasets collected with participants’ informed consent under the ethical approvals of their respective institutions.

### Study design

Models were trained exclusively on pooled healthy controls from all datasets and split into training, validation, and testing sets (70%/20%/10%) using a fixed random seed. Multiple sites and scanners were included in the training set to lessen the effect of site-specific noise and improve generalization. The split was performed at the scan level. Because DLBS is longitudinal (up to three imaging waves per participant), the test set was restricted to participants with no scans in the training or validation sets. This excluded 73 DLBS test scans from 65 participants and left 81 HC test scans from 80 participants (one DLBS participant contributed two scans, both in the test set). AD and ALS subjects were held out entirely for downstream analysis.

### Proposed model

We propose a dual-task 3D convolutional autoencoder with a symmetric residual encoder–decoder structure (Fig 1). The encoder, composed of four downsampling ResNet blocks [28], produces a compact latent representation from which chronological age is predicted via a regression head. The decoder reconstructs the input volume, providing auxiliary supervision to regularize the latent space. This reconstruction task is learned for 50 epochs before including the age regression task. The model outputs a scalar age prediction and reconstructed image, while only the age prediction is used for evaluation. The network was trained for 200 epochs with the Adam optimizer and a cosine annealing schedule.

**Fig 1.**
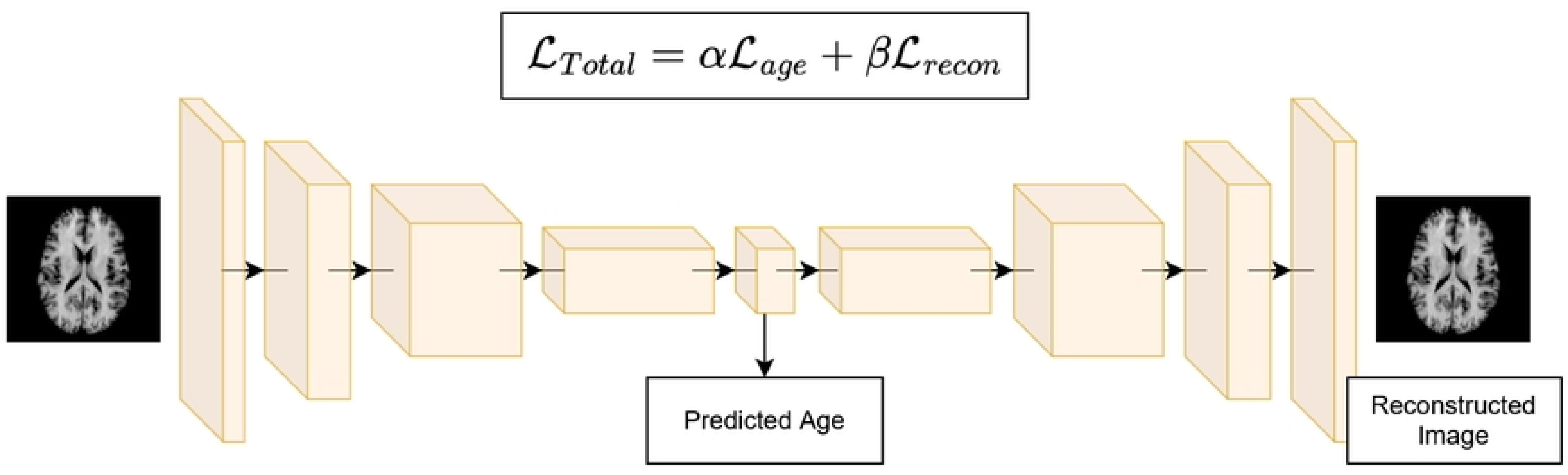
Model architecture. As an auxiliary task, the network learns a latent representation of anatomical structure from the reconstruction loss. The model predicts age from the bottleneck of the autoencoder from an age head operating on this structured latent space.

### Baseline model

We trained the baseline SFCN-reg model [5] using identical preprocessing and dataset splits. Optimization followed the protocol of Leonardsen et al. [5], using stochastic gradient descent with mean squared error loss, an 80-epoch schedule, and stepwise learning-rate decay. SFCN-reg was selected as the baseline because of its strong cross-dataset generalization and computational efficiency [5, 13], its continued use and refinement as a benchmark [35], and its well-validated preprocessing framework, which provided a consistent environment for comparison.

### Prediction bias correction

Predicted age bias was corrected using a linear adjustment as described by Popescu et al. [17]. PAD was computed on the HC training set and a regression line was fitted against chronological age. This linear bias correction was calculated and applied independently to both models for evaluation.

For the benchmark comparison on healthy controls (Table 2), PAD was additionally corrected for age and sex to remove the bias remaining in the HC test set after this age-only correction. For each model, a linear regression (PAD *∼* age + sex) was fitted to the HC test scans using a leave-one-out scheme, in which the

**Table 2.** Benchmarking model performance.

| **Study** | **Architecture** | **MAE (years)** | **Mean PAD ± SD (years)** |
|---|---|---|---|
| Leonardsen et al. [5]<sup>*a*</sup> | SFCN-reg | 4.56 | 0.02 ± 6.06 |
| Proposed model | Dual task autoencoder | 5.19 | 0.03 ± 7.13 |

MAE: Mean Absolute Error; PAD: Predicted Age Difference; SD: Standard Deviation. <sup>*a*</sup>Retrained on our data. Both models were evaluated on the same 81 HC test scans. Values are corrected for age and sex using leave-one-out linear regression (PAD ∼ age + sex) fitted on the HC test scans. Values before this correction: SFCN-reg, MAE 4.82, PAD −0.34 ± 6.40; proposed model, MAE 4.95, PAD 0.34 ± 7.10 (Table 3 reports the mean PAD before this correction for all groups; Figs 2–4 use a different adjustment, Eq 1).

PAD of each scan was corrected with the regression fitted on the other 80 scans. Mean absolute error (MAE) was then calculated as the mean absolute corrected PAD. Absolute errors of the two models on the same scans were compared using Wilcoxon signed-rank tests, with and without this additional correction. This leave-one-out correction was used only for the benchmark comparison. All other analyses started from PAD after the age-only bias correction. The separate age and sex adjustment used for the group comparison and for Figs 2–4 is described below.

**Fig 2.**
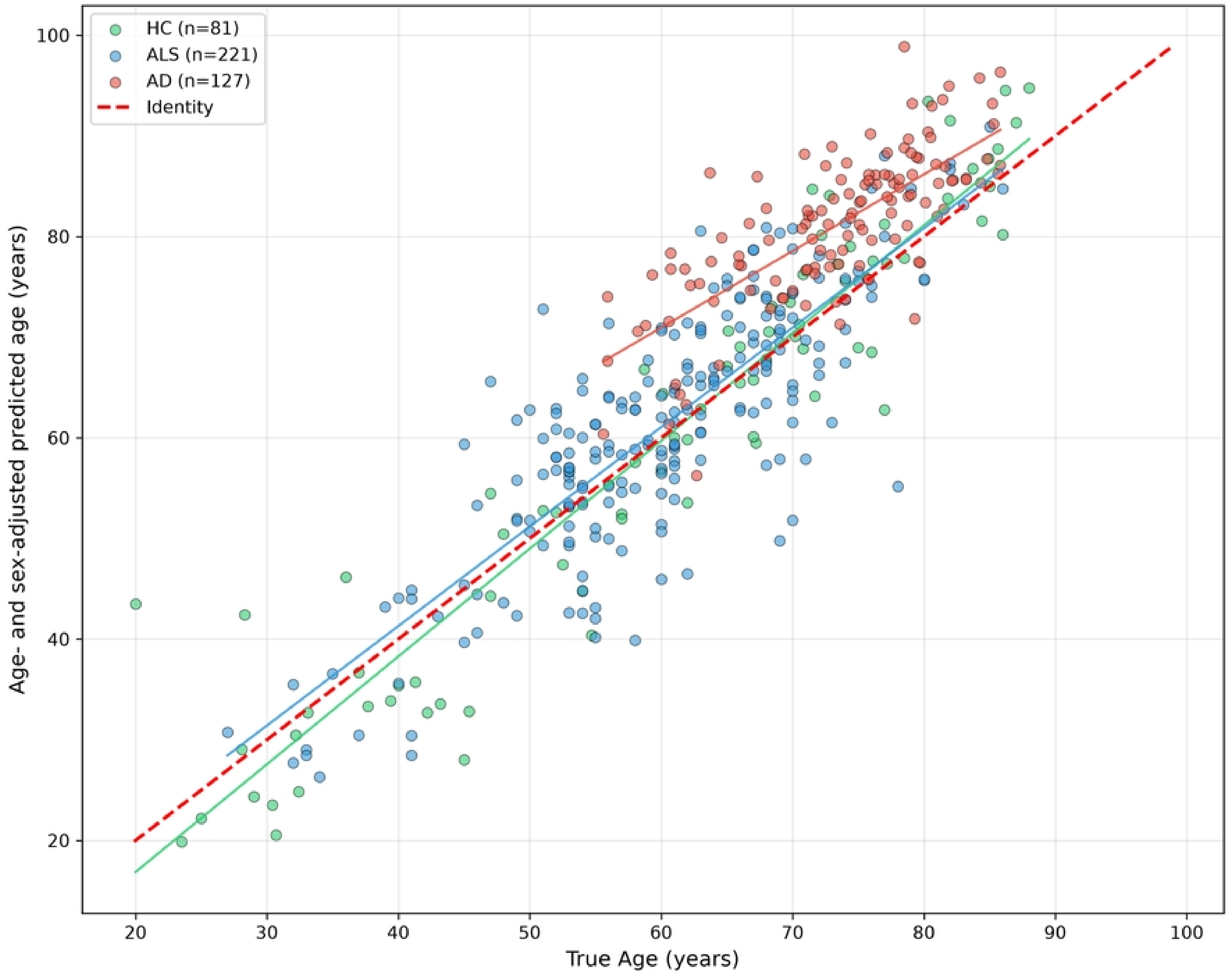
Scatter plot of chronological vs. age- and sex-adjusted predicted age showing regression lines for each group against the identity line (predicted = actual age). Adjusted predicted age is chronological age plus PAD adjusted for age and sex (PAD *∼* group + age + sex; Eq 1). The line of best fit for the HC test group (green, *n* = 81) crosses the identity line (dashed) at approximately 64 years, lying below it at younger ages and above it at older ages. Its slope (1.07) exceeds 1 because the age slope shared by all groups over-corrects HC. The line of best fit for the AD group (red, *n* = 127) lies above the identity line across the group’s age range, by 12.0 years at the youngest age and 4.8 years at the oldest, and the line of best fit for the ALS group (blue, *n* = 221) lies slightly above it throughout (0.8 to 1.4 years). Plotting code was generated with Claude Code (see Materials and methods).

**Fig 3.**
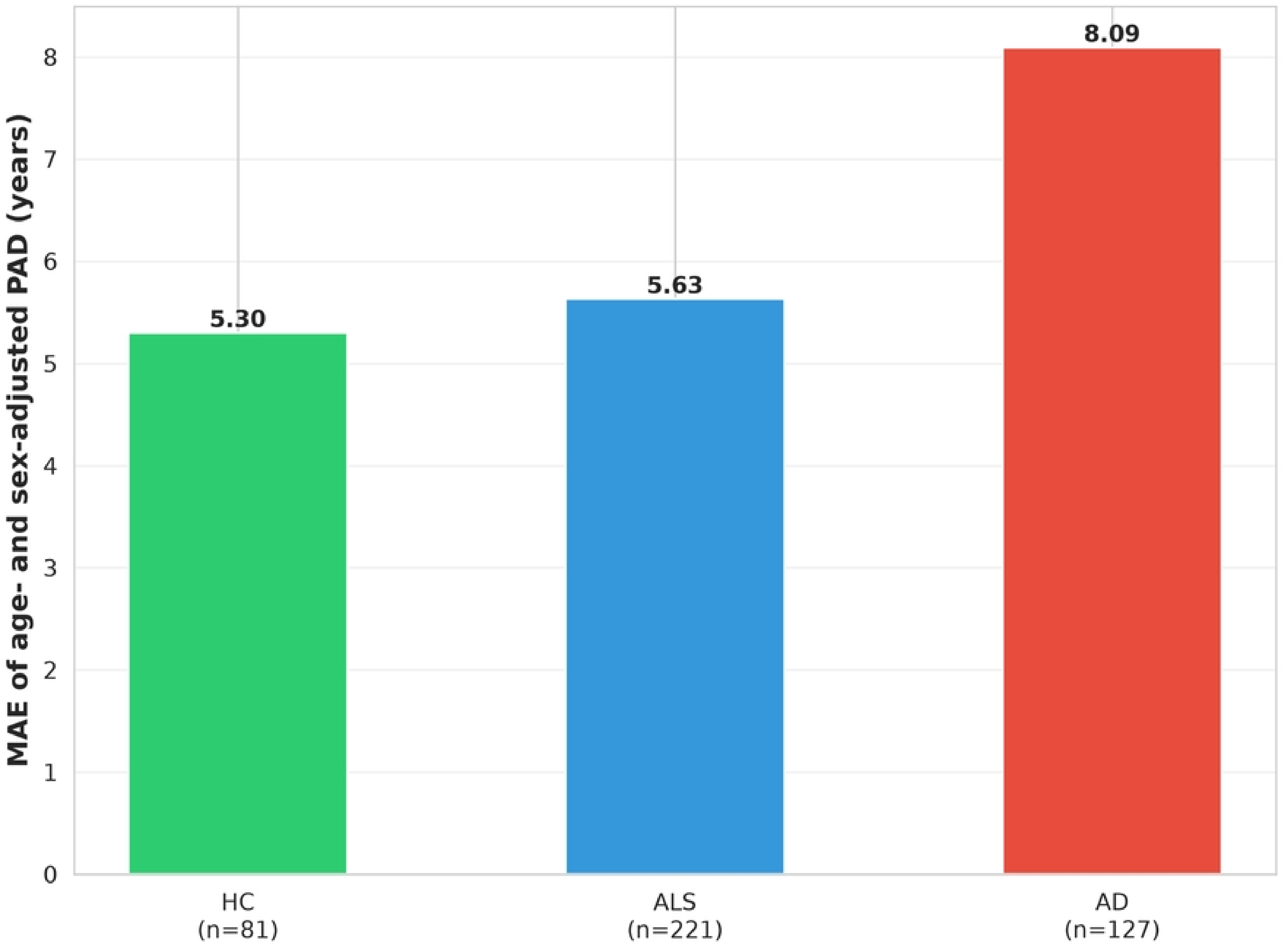
Mean absolute error (MAE) of age- and sex-adjusted PAD by group, showing increasing deviation from chronological aging in neurodegenerative cohorts. Bars are the mean absolute value of PAD adjusted for age and sex (PAD *∼* group + age + sex; Eq 1): 5.30 years in HC (*n* = 81), 5.63 years in ALS (*n* = 221), and 8.09 years in AD (*n* = 127). Before this adjustment, MAE was 4.95, 5.81, and 7.18 years, respectively. The HC value differs from the MAE in Table 2 (5.19 years), which uses a leave-one-out correction fitted to HC only and should be used to assess prediction accuracy. Plotting code was generated with Claude Code (see Materials and methods).

**Fig 4.**
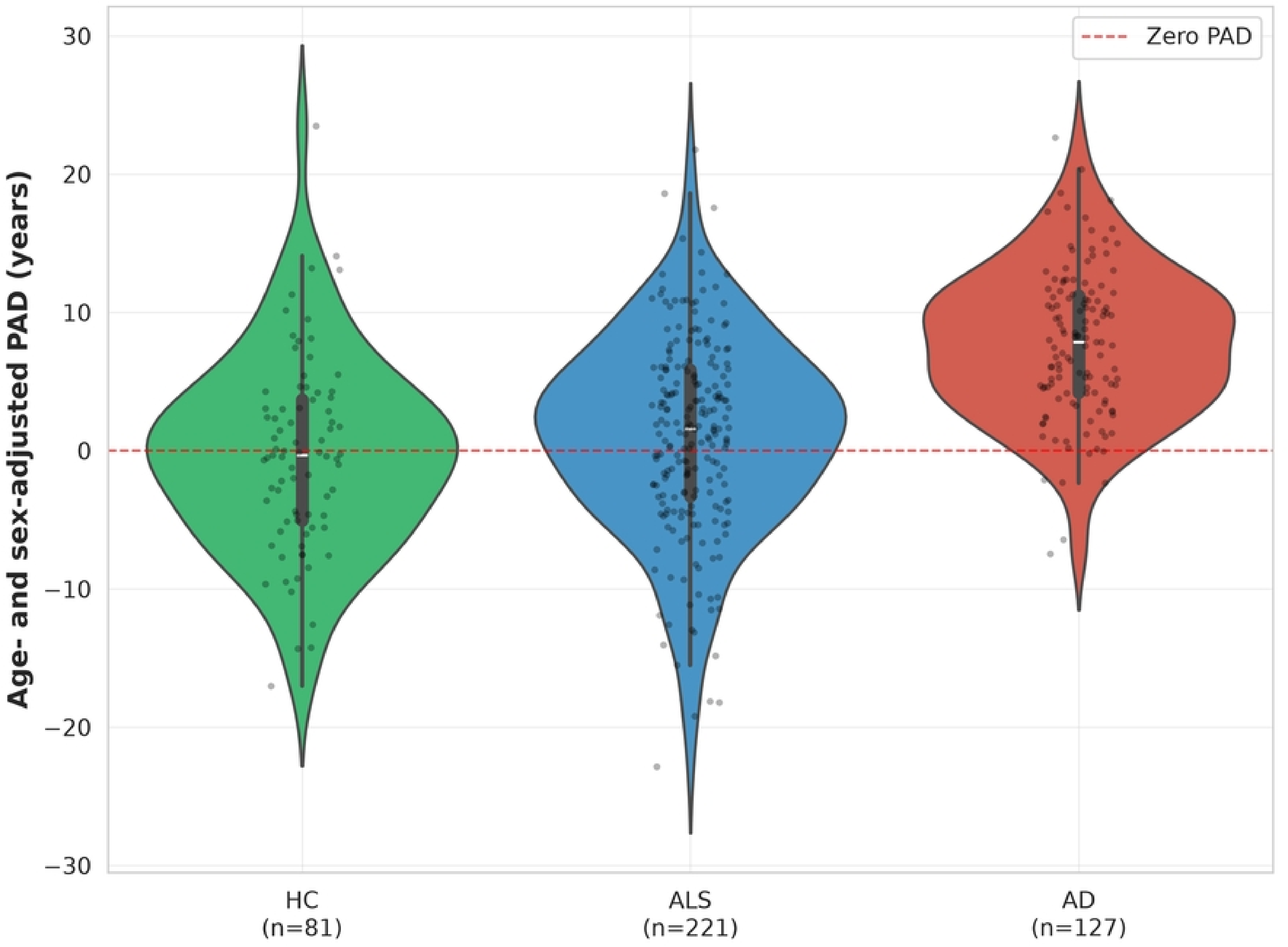
Violin plots illustrating the distribution of age- and sex-adjusted PAD by group. PAD was adjusted for age and sex (PAD *∼* group + age + sex; Eq 1). The AD group is shifted above the zero PAD line (7.76 *±* 5.37 years), with a small, non-significant increase in PAD in the ALS group (1.06 *±* 7.11 years) relative to HC (*−*0.30 *±* 7.00 years). Values are adjusted mean *±* SD and differ from the unadjusted values in Table 3; the differences between the adjusted means (AD, 8.07 years; ALS, 1.37 years) are those tested in that table. Points are individual scans, inner bars show the interquartile range, and white lines show the median. Plotting code was generated with Claude Code (see Materials and methods).

**Table 3.** Group-wise PAD statistics and significance testing.

| **Group** | ***n*** | **Mean PAD ± SD (years)** | ***p*-value** | **Cohen’s *d*** |
|---|---|---|---|---|
| AD | 127 | 6.49 ± 5.81 | < 0.0001 | 1.27 |
| ALS | 221 | 1.56 ± 7.29 | 0.145 | 0.19 |
| HC | 81 | 0.34 ± 7.10 | — | — |

*n* is the number of test scans (one per participant, except for one HC participant with two). Means and SDs are unadjusted for age and sex. *p*-values and Cohen’s *d* represent comparisons against the HC group, adjusted for age and sex using a linear model (PAD ∼ group + age + sex) with heteroskedasticity-robust standard errors. Adjusted differences from HC: AD, 8.07 years (95% CI 6.20 to 9.93); ALS, 1.37 years (95% CI −0.47 to 3.20).

### Interpretability via Grad-CAM

We computed 3D Grad-CAM maps [36, 37] with respect to the scalar age output using the last encoder layer. Grad-CAM produces gradient-weighted localization maps from deep convolutional features to see network activations (i.e., where the network is “looking”) [36]. The attention maps, computed for all AD and ALS participants, were restricted to brain voxels using a mask derived from FreeSurfer and L1-normalized prior to averaging. In order to visualize group-wise patterns in activations, cohort-average maps were calculated as the voxel-wise average of the aligned disease group activation maps.

### Group-wise comparison of predicted age differences

Predicted Age Difference (PAD) was computed as the difference between predicted brain age and chronological age. Group-wise statistics were calculated for each diagnostic category (HC, AD, and ALS). Differences in PAD between each disease group and HC were tested using a linear model (PAD *∼* group + age + sex) fitted by ordinary least squares to all 429 HC, AD, and ALS test scans, with heteroskedasticity-robust (HC3) standard errors. Effect sizes were expressed as Cohen’s *d*, computed as the age- and sex-adjusted group difference divided by the pooled SD of unadjusted PAD in the two groups: 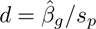, where 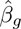 is the fitted coefficient for disease group *g* relative to HC and 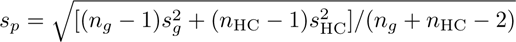

The group figures (Figs 2–4) show PAD adjusted for age and sex with this same model. The adjusted PAD of each scan was calculated as

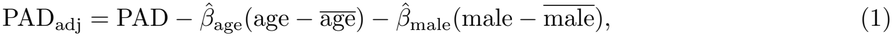

where male is 1 for male and 0 for female participants, 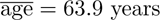 years and 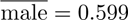 are the means over the 429 test scans, and the fitted coefficients were 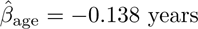 years of PAD per year of age and 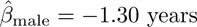 years. The group coefficients were not removed, so differences between the group means of adjusted PAD equal the adjusted group differences tested in Table 3. Adjusted predicted age (Fig 2) is chronological age plus adjusted PAD, and the MAE in Fig 3 is the mean absolute adjusted PAD.

Adjusted values are shown because the test groups differed in age and sex: mean age was 73.3 years in AD and 60.0 years in both HC and ALS, and 58% of AD, 64% of ALS, and 52% of HC scans were from male participants. PAD also still decreased with age within the AD (*r* = *−*0.50) and ALS (*r* = *−*0.22) groups after the age-only bias correction, which was fitted on HC training data. Differences in unadjusted PAD therefore partly reflect group demographics. Using the model from the significance tests means that the figures show the same group differences that were tested, and fitting it to all 429 scans bases the age and sex effects on more data than the 81 HC scans alone. This adjustment has three limitations. First, it assumes one age slope for all groups, although the slopes differed (group *×* age interaction, *p* = 0.002), mainly because PAD decreased more steeply with age in AD. The shared slope is steeper than that of HC alone (*−*0.07 years per year), so HC are over-corrected for age. Second, the adjusted means and MAE depend on the reference age and sex, whereas the differences between adjusted group means do not. Third, adjusted predicted ages are calculated using chronological age. Adjusted MAE and adjusted predicted ages therefore describe group deviation and do not measure prediction accuracy, for which Table 2 should be used.

For all subsequent correlation analyses, partial Pearson correlations were used, controlling for age, sex, and FreeSurfer estimated total intracranial volume (eTIV) for regional volumes, and for age and sex for cortical thickness measures and clinical metrics. Multiple comparison correction was performed using the Benjamini-Hochberg False Discovery Rate (FDR) procedure (*q <* 0.05, reported as *p*_FDR_) applied separately within each cohort for the clinical analyses (four measures each for AD and ALS) and for the regional analyses (all FreeSurfer features within each cohort).

### PAD correlations with regional features and clinical metrics

Clinical metrics were acquired from the CALSNIC (ALS) and ADNI (AD) datasets to evaluate the association of PAD to functional and cognitive impairment. For AD, measures included: Mini-Mental State Examination (MMSE), Clinical Dementia Rating Scale Sum of Boxes (CDR-SB), and Alzheimer’s Disease Assessment Scale cognitive subscales (ADAS11 and ADAS13). For ALS, measures included: Revised ALS Functional Rating Scale Total Score (ALSFRS-R), Edinburgh Cognitive and Behavioural ALS Screen (ECAS), symptom duration, and disease progression rate, defined as (48 *− current ALSFRS-R*) / *Symptom Duration*, with units of points per month.

Regional brain structural measures from FreeSurfer (cortical thickness and its standard deviation for each Desikan-Killiany region, and subcortical, ventricular, and corpus callosum volumes) were also correlated with PAD to identify regions associated with accelerated or decelerated global aging as defined by the model. Global volumetric measures were excluded to ensure regional specificity.

Analyses were conducted separately for AD and ALS cohorts. For regional features, we report the 20 strongest associations, with all significant associations reported in S1 Table (AD) and S2 Table (ALS). In addition to FDR adjustment, we also report significance under the more conservative Bonferroni correction (Family-wise Error Rate = 0.05).

### Use of artificial intelligence tools

Claude Code using Claude Opus 5.5 was used to generate Python code for the statistical analyses and figures. This code was used to recompute the results after scans from test participants who also had scans in the training set were removed, perform the age and sex-adjusted group comparisons and healthy control benchmark correction, compute the partial correlations of PAD with clinical and regional measures, and generated code to produce Figs 2–4.

## Results

### Model performance on healthy controls

The brain age prediction models are considered normative models; thus, we compare the age prediction accuracy across exclusively the HC in the test set (*n* = 81 scans) to verify our model. Our proposed framework achieved a mean absolute error (MAE) of 5.19 years and a mean PAD of 0.03 years after correction for age and sex. As shown in Table 2, its accuracy was lower than that of SFCN-reg [5] (MAE = 4.56 years) when both models were trained and tested on the same data. The paired difference in absolute error was 0.63 years in favour of SFCN-reg after this correction (Wilcoxon signed-rank test, *p* = 0.04), but the models did not differ significantly before it (0.13 years, *p* = 0.59).

While achieving a low MAE in healthy controls is a standard benchmark, the accuracy of predictions in the normal population does not always equate to clinical utility. Bashyam et al. [38] demonstrated that prioritizing models solely on their fit to healthy aging can produce a less informative PAD, whereas moderately fit models often provide greater separation between healthy individuals and clinical cohorts. An optimal brain age model must balance the normal population aging fit with the ability to preserve pathological deviations. Although our model’s accuracy was lower than that of the benchmark, its PAD still separated AD from controls with a large effect (Table 3).

### Group differences in brain age prediction

To assess the utility of our deep learning framework to detect deviations from normal brain aging in disease, we compared PAD between the AD, ALS, and HC groups. Positive PAD indicates apparent acceleration in brain aging and structural resemblances to that of an older individual.

The model demonstrated differing sensitivity to the two disease groups. As shown in Fig 2, after adjustment for age and sex, healthy controls were centered close to the identity line (predicted age = chronological age), the AD group showed a clear upward shift, and the ALS group showed only a small shift. The group-wise significant difference tests are detailed in Table 3.

The AD group (*n* = 127) exhibited the most profound acceleration, with a Mean PAD of 6.49 *±* 5.81 years. After adjustment for age and sex, this difference was highly significant (*p <* 0.0001) with a large effect size (Cohen’s *d* = 1.27). The ALS group (*n* = 221) showed a small elevation in PAD (1.56 *±* 7.29 years) that was not statistically significant after adjusting for age and sex (*p* = 0.145; Cohen’s *d* = 0.19). Adjusted for age and sex (Eq 1), mean PAD was *−*0.30 years in HC, 1.06 years in ALS, and 7.76 years in AD (Fig 4), and the mean absolute PAD was 5.30, 5.63, and 8.09 years, respectively (Fig 3).

### Clinical and regional correlation analysis

Correlation analysis identified significant relationships between PAD and specific clinical and structural features. In the AD cohort, PAD was associated with ventricular enlargement and with cortical thinning across temporal and parietal association cortex (Table 4). The strongest associations were with lateral ventricular volume (right, *r* = 0.45; left, *r* = 0.43) and right inferior lateral ventricular volume (*r* = 0.43), and with thinning of the left supramarginal gyrus (*r* = *−*0.42), left precuneus (*r* = *−*0.39), and right middle temporal cortex (*r* = *−*0.39). Entorhinal thinning was also associated with higher PAD (left, *r* = *−*0.32). In total, 58 regional features were significantly associated with PAD (S1 Table), extending across temporal, parietal, frontal, insular, and occipital cortex and subcortical structures. Hippocampal volume was not among them. Higher PAD was associated with poorer performance on all four clinical measures, most strongly ADAS-13 (*r* = 0.40) and ADAS-11 (*r* = 0.38), and more weakly MMSE (*r* = *−*0.24) and CDR-SB (*r* = 0.18) (Table 5).

**Table 4.** Regional associations with PAD in AD.

| **#** | **Feature** | ***r* (adjusted)** | ***p*<sub>FDR</sub> (adjusted)** | **Sig.** |
|---|---|---|---|---|
| 1 | R Lateral Ventricle Vol. | 0.454 | 2.1 × 10<sup>−5</sup> | ** |
| 2 | R Inferior Lateral Ventricle Vol. | 0.428 | 4.9 × 10<sup>−5</sup> | ** |
| 3 | L Lateral Ventricle Vol. | 0.425 | 4.9 × 10<sup>−5</sup> | ** |
| 4 | L Supramarginal CT | −0.419 | 5.0 × 10<sup>−5</sup> | ** |
| 5 | L Precuneus CT | −0.393 | 2.1 × 10<sup>−4</sup> | ** |
| 6 | R Middle Temporal CT | −0.386 | 2.5 × 10<sup>−4</sup> | ** |
| 7 | R Precuneus CT | −0.370 | 5.4 × 10<sup>−4</sup> | ** |
| 8 | L Fusiform CT | −0.361 | 7.4 × 10<sup>−4</sup> | ** |
| 9 | L Inferior Temporal CT | −0.360 | 7.4 × 10<sup>−4</sup> | ** |
| 10 | L Middle Temporal CT | −0.348 | 0.0012 | ** |
| 11 | L Superior Parietal CT | −0.342 | 0.0014 | ** |
| 12 | Corpus Callosum Mid-Anterior Vol. | −0.343 | 0.0014 | ** |
| 13 | L Superior Temporal CT | −0.339 | 0.0015 | ** |
| 14 | R Inferior Parietal CT | −0.334 | 0.0017 | ** |
| 15 | L Inferior Parietal CT | −0.326 | 0.0023 | ** |
| 16 | L Entorhinal CT | −0.324 | 0.0023 | ** |
| 17 | L Inferior Lateral Ventricle Vol. | 0.324 | 0.0023 | ** |
| 18 | 5th Ventricle Vol. | −0.324 | 0.0023 | ** |
| 19 | R Supramarginal CT | −0.315 | 0.0032 | * |
| 20 | R Fusiform CT | −0.310 | 0.0038 | * |

Partial correlations adjusted for age and sex, and additionally for eTIV for volumes. \* *p*<sub>FDR</sub> < 0.05; \*\* *p*<sub>Bonf</sub> < 0.05. Top 20 of 58 significant features are shown for AD (*n* = 127). All are listed in S1 Table. CT: Cortical Thickness; Vol: Volume; L/R: Left/Right.

**Table 5.** Correlations between PAD and clinical metrics.

| **Clinical metric** | ***r* (adjusted)** | ***p*<sub>FDR</sub> (adjusted)** | ***n*** | **Sig.** |
|---|---|---|---|---|
| *AD group* |  |  |  |  |
| ADAS-13 | 0.402 | 1.8 × 10<sup>−5</sup> | 124 | ** |
| ADAS-11 | 0.380 | 2.7 × 10<sup>−5</sup> | 126 | ** |
| MMSE | −0.242 | 0.009 | 127 | ** |
| CDR-SB | 0.178 | 0.047 | 127 | * |
| *ALS group* |  |  |  |  |
| Symptom Duration | 0.124 | 0.144 | 214 |  |
| ECAS Total Score | −0.179 | 0.048 | 199 | ** |
| ALSFRS-R Total Score | −0.002 | 0.981 | 214 |  |
| Disease Progression Rate | 0.023 | 0.981 | 210 |  |

Partial correlations adjusted for age and sex. \* *p*<sub>FDR</sub> < 0.05; \*\* *p*<sub>Bonf</sub> < 0.05, corrected within each cohort. Subjects with missing clinical scores were excluded.

In the ALS cohort, regional associations involved deep grey matter, commissural, and ventricular structures rather than cortical thinning (Table 6). Higher PAD was associated with smaller hippocampal (left, *r* = *−*0.44; right, *r* = *−*0.40), thalamic (left, *r* = *−*0.41; right, *r* = *−*0.38), nucleus accumbens (*r* = *−*0.39 bilaterally), and putamen (*r* = *−*0.33 to *−*0.34) volumes, with reduced volume in all five callosal segments (strongest central, *r* = *−*0.40), and with ventricular enlargement (third ventricle, *r* = 0.42; left lateral ventricle, *r* = 0.41). In total, 39 regional features were significantly associated with PAD (S2 Table), including the amygdala, caudate, pallidum, and cerebellar cortex. Cortical associations were fewer and weaker (*|r| ≤* 0.30), involving parahippocampal, entorhinal, superior frontal, medial orbitofrontal, and postcentral cortex. Precentral cortical thickness was not significantly associated with PAD. The only association involving precentral or paracentral cortex was a weak positive association with the variability (SD) of right paracentral thickness (*r* = 0.19). Among clinical measures, higher PAD was weakly associated with lower ECAS total score (*r* = *−*0.18, *p*_FDR_ = 0.048), but not with ALSFRS-R, disease progression rate, or symptom duration (Table 5).

**Table 6.**
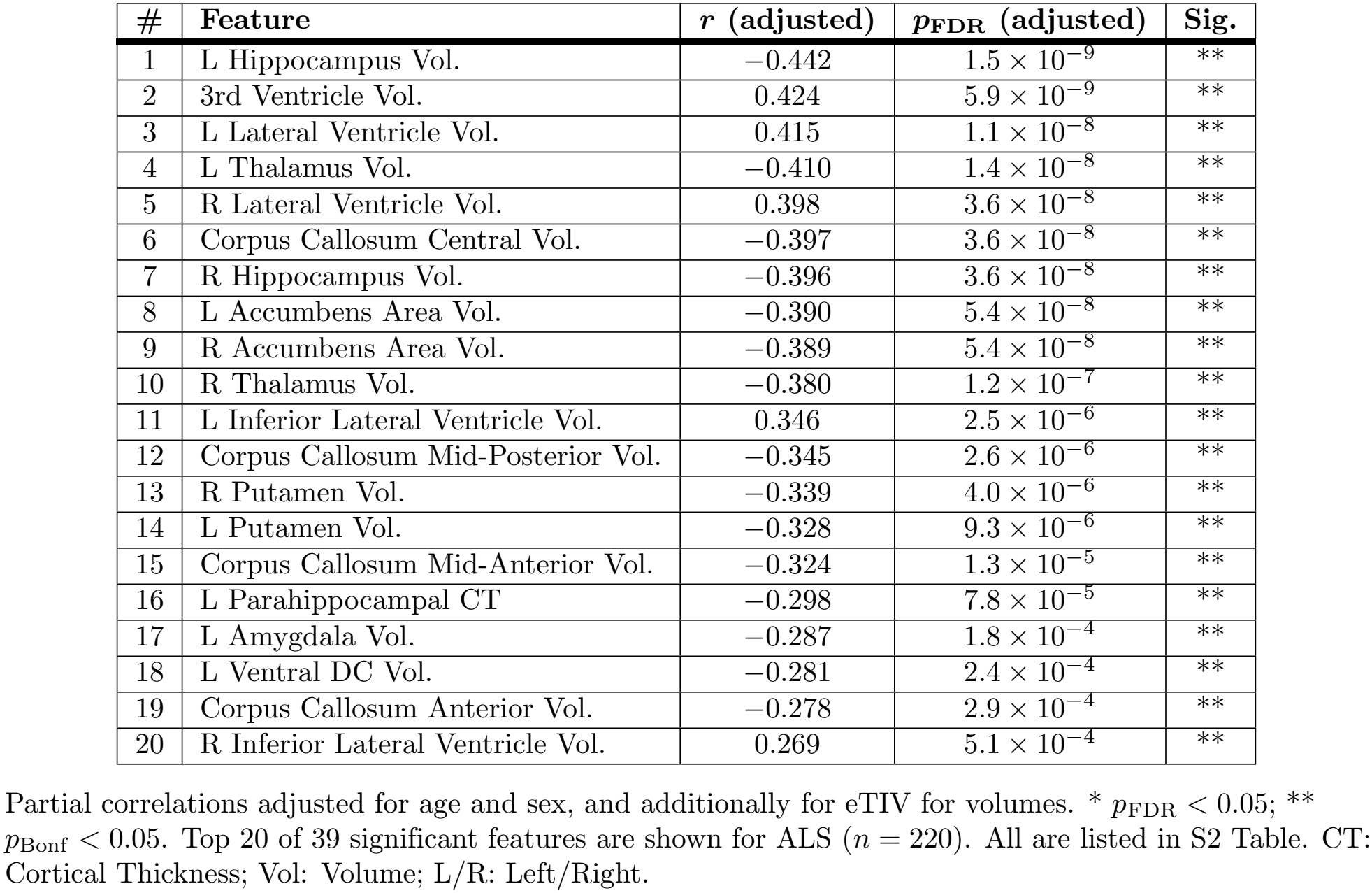
Regional associations with PAD in ALS.

| **#** | **Feature** | ***r* (adjusted)** | ***p*<sub>FDR</sub> (adjusted)** | **Sig.** |
|---|---|---|---|---|
| 1 | L Hippocampus Vol. | −0.442 | 1.5 × 10<sup>−9</sup> | ** |
| 2 | 3rd Ventricle Vol. | 0.424 | 5.9 × 10<sup>−9</sup> | ** |
| 3 | L Lateral Ventricle Vol. | 0.415 | 1.1 × 10<sup>−8</sup> | ** |
| 4 | L Thalamus Vol. | −0.410 | 1.4 × 10<sup>−8</sup> | ** |
| 5 | R Lateral Ventricle Vol. | 0.398 | 3.6 × 10<sup>−8</sup> | ** |
| 6 | Corpus Callosum Central Vol. | −0.397 | 3.6 × 10<sup>−8</sup> | ** |
| 7 | R Hippocampus Vol. | −0.396 | 3.6 × 10<sup>−8</sup> | ** |
| 8 | L Accumbens Area Vol. | −0.390 | 5.4 × 10<sup>−8</sup> | ** |
| 9 | R Accumbens Area Vol. | −0.389 | 5.4 × 10<sup>−8</sup> | ** |
| 10 | R Thalamus Vol. | −0.380 | 1.2 × 10<sup>−7</sup> | ** |
| 11 | L Inferior Lateral Ventricle Vol. | 0.346 | 2.5 × 10<sup>−6</sup> | ** |
| 12 | Corpus Callosum Mid-Posterior Vol. | −0.345 | 2.6 × 10<sup>−6</sup> | ** |
| 13 | R Putamen Vol. | −0.339 | 4.0 × 10<sup>−6</sup> | ** |
| 14 | L Putamen Vol. | −0.328 | 9.3 × 10<sup>−6</sup> | ** |
| 15 | Corpus Callosum Mid-Anterior Vol. | −0.324 | 1.3 × 10<sup>−5</sup> | ** |
| 16 | L Parahippocampal CT | −0.298 | 7.8 × 10<sup>−5</sup> | ** |
| 17 | L Amygdala Vol. | −0.287 | 1.8 × 10<sup>−4</sup> | ** |
| 18 | L Ventral DC Vol. | −0.281 | 2.4 × 10<sup>−4</sup> | ** |
| 19 | Corpus Callosum Anterior Vol. | −0.278 | 2.9 × 10<sup>−4</sup> | ** |
| 20 | R Inferior Lateral Ventricle Vol. | 0.269 | 5.1 × 10<sup>−4</sup> | ** |

Partial correlations adjusted for age and sex, and additionally for eTIV for volumes. \* *p*<sub>FDR</sub> < 0.05; \*\* *p*<sub>Bonf</sub> < 0.05. Top 20 of 39 significant features are shown for ALS (*n* = 220). All are listed in S2 Table. CT: Cortical Thickness; Vol: Volume; L/R: Left/Right.

### Activation maps

Group-average Grad-CAM maps showed broadly similar shared network activations for age prediction in AD and ALS groups (Fig 5). In both groups, the network consistently attended to a global core of frontal and periventricular regions with additional attention in inferior temporal regions. The groups differed mainly in intensity and lateralization of attention.

**Fig 5.**
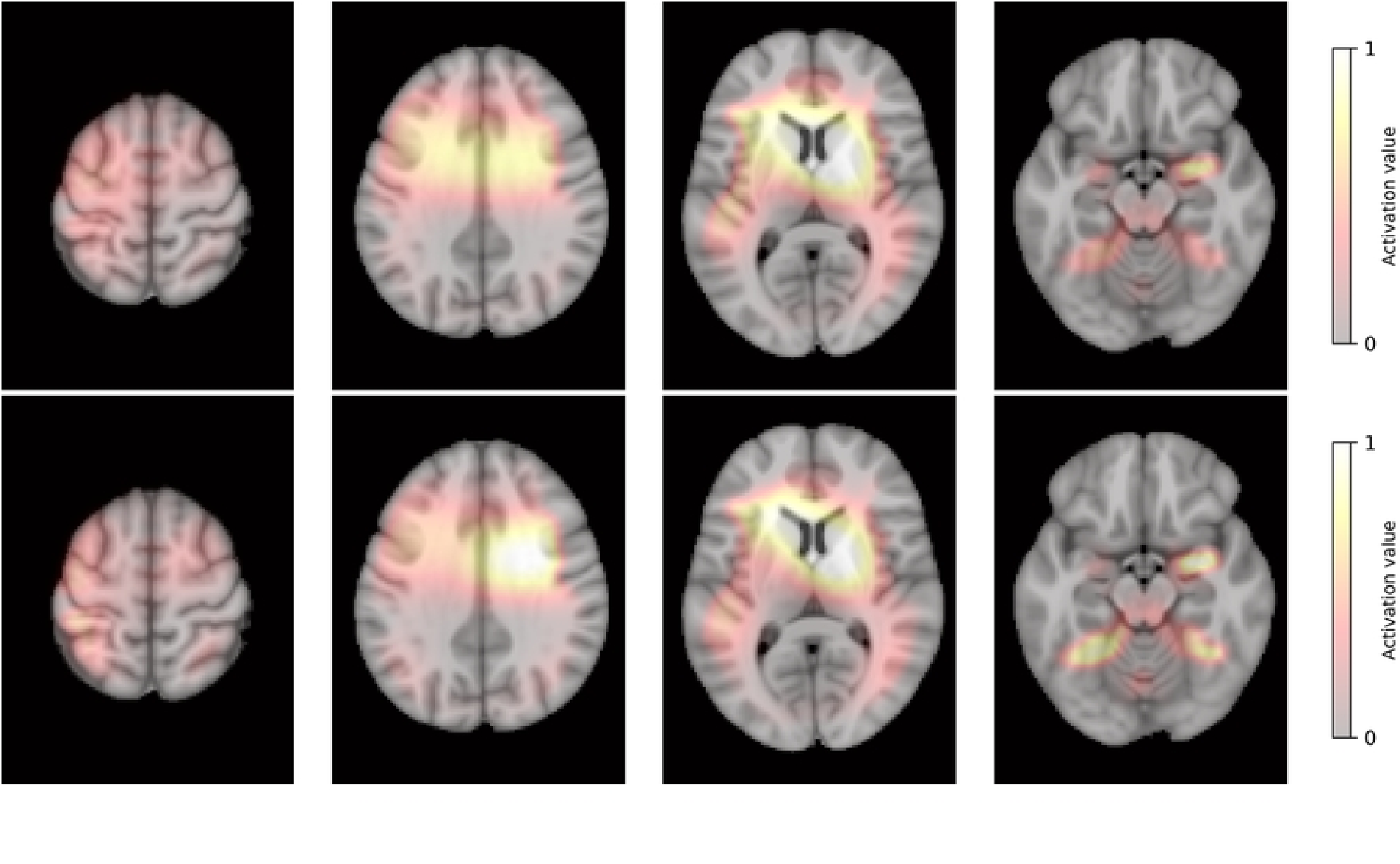
Group-average Grad-CAM activations for AD (top) and ALS (bottom). Both groups show broadly similar attention to frontal, periventricular, and inferior temporal regions.

## Discussion

### Brain age as an index of aging-aligned neurodegeneration

Brain age models trained on healthy individuals learn the structural features of normal aging: ventricular and sulcal enlargement, cortical thinning, and loss of white matter volume. These changes are most pronounced in late-maturing association cortex. A positive PAD therefore shows that an individual’s brain resembles the morphology of older healthy brains. It does not show that the brain has undergone the same biological process as aging and the two should not be seen as interchangeable or confused. A network of mainly higher-order regions that develops late in adolescence also shows accelerated degeneration in old age and this same network recapitulates the pattern of abnormalities seen in AD [21]. Brain age should therefore be most sensitive to diseases whose pathology overlaps with this aging-vulnerable architecture and less sensitive to diseases that begin in systems less affected by aging. AD and ALS provide a useful contrast, as the two diseases differ in how much their anatomical targets overlap with normal aging.

Our results are consistent with this framework. The AD group showed a large increase in apparent brain age (mean PAD = 6.49 years, *p <* 0.0001, *d* = 1.27), closely matching the approximately 6-year elevation reported previously in AD [4]. The ALS group showed a small, non-significant elevation (mean PAD = 1.56 years, *p* = 0.145, *d* = 0.19), similar in magnitude to the 1.77 years reported in a recent sporadic ALS cohort [26] and consistent with the absence of a group-level increase reported by Hermann et al. [25]. The effect sizes have direct clinical meaning. Assuming approximately normal distributions, the AD and HC PAD distributions overlap by roughly 53% (*d* = 1.27), and the ALS and HC distributions by roughly 92% (*d* = 0.19). Even in AD, therefore, PAD could not reliably distinguish an individual patient from a healthy control, and in ALS the two distributions are nearly indistinguishable. The small, non-significant effect in ALS may partly reflect the focal nature of the disease. Changes confined primarily to motor regions contribute little to an overall whole-brain estimate, so global brain age may appear near normal unless pathology has extended appreciably to extra-motor regions. The regional associations support this contrast. Despite a smaller sample, AD showed more significant associations (58 vs. 39), spanning the cortex, whereas the strongest associations in ALS involved deep grey matter, commissural, and ventricular structures.

### Alzheimer’s disease: PAD reflects the extent of AD-related atrophy

In AD, PAD was most strongly associated with enlargement of the lateral ventricles (*r* = 0.43–0.45) and temporal horns (right, *r* = 0.43; left, *r* = 0.32) and with cortical thinning across temporoparietal association cortex, including the supramarginal gyrus (*r* = *−*0.42), precuneus (*r* = *−*0.39), and lateral and inferior temporal cortex (*r* = *−*0.34 to *−*0.39). Associations also extended to medial temporal structures, with entorhinal thinning (*r* = *−*0.32) and enlargement of the temporal horn, which borders the hippocampus.

Together, these regions closely match the cortical signature of AD, in which regional thinning tracks symptom severity [20]. The precuneus and inferior parietal cortex are posterior hubs of the default mode network and sites of amyloid deposition in AD [39], and the spread of atrophy into temporoparietal association cortex is closely tied to cognitive decline and clinical progression [40]. Associations extended well beyond these regions, encompassing frontal, insular, and occipital cortex and subcortical structures (58 significant features; S1 Table), consistent with the widespread atrophy of established AD. Notably, hippocampal volume was not significantly associated with PAD despite associations with entorhinal, parahippocampal, and temporal horn measures, possibly because hippocampal atrophy is already advanced and varies less between patients with established dementia.

PAD was associated with all four clinical measures, most strongly ADAS-13 (*r* = 0.40) and ADAS-11 (*r* = 0.38), and more weakly MMSE (*r* = *−*0.24) and CDR-SB (*r* = 0.18). This is consistent with earlier reports linking brain age to cognitive impairment [4, 41]. The weaker associations with MMSE and CDR-SB may reflect the coarser resolution of these measures within a group already diagnosed with AD.

### ALS: PAD reflects subcortical and extra-motor involvement rather than motor cortex degeneration

In ALS, precentral cortical thickness was not among the features significantly associated with PAD (S2 Table), despite motor cortex degeneration being the structural hallmark of the disease. Of the 39 significant regional features, the strongest were subcortical, commissural, and ventricular: smaller hippocampal (*r* = *−*0.44), thalamic (*r* = *−*0.41), nucleus accumbens (*r* = *−*0.39), putamen (*r* = *−*0.34), and amygdala (*r* = *−*0.29) volumes, and larger third and lateral ventricles. Cortical associations were fewer and weaker. Caudate, hippocampal, and accumbens atrophy are recognized subcortical features of ALS, present even in patients without the *C9orf72* repeat expansion [42], and hippocampal involvement in ALS has been described across clinical, radiological, and pathological studies [43]. The striatal (accumbens, putamen, caudate) and anteromedial temporal (hippocampus, amygdala, parahippocampal and entorhinal cortex) associations correspond to stages 3 and 4 of the sequential pTDP-43 spread described neuropathologically [22], and the weaker associations with medial orbitofrontal and postcentral cortex also fall within stage 3 regions. The corresponding white matter tracts, the corticostriatal pathway and the perforant path, show the predicted pattern of involvement in vivo on diffusion imaging [44]. In contrast, the middle frontal gyrus, which characterizes stage 2, was not associated with PAD, so the correspondence is partial.

PAD was also associated with bilateral thalamic volume (left, *r* = *−*0.41; right, *r* = *−*0.38). The thalamus relays motor, sensory, cognitive, and behavioural circuits, and thalamic pathology in ALS is selective: patients without the *C9orf72* repeat expansion show preferential involvement of the ventral lateral and ventral anterior (“motor”) nuclei, consistent with extrapyramidal motor degeneration, whereas carriers show a distinct pattern of thalamic involvement [45, 46].

These findings suggest that PAD in ALS mainly reflects subcortical and extra-motor involvement rather than motor cortex degeneration. Some associated structures, including the putamen, pallidum, thalamus, and central corpus callosum, participate in motor circuits, so PAD is not entirely insensitive to motor system pathology as a whole. Instead, it appears insensitive to the focal cortical changes of upper motor neuron degeneration. Motor cortex atrophy in ALS is focal and modest in magnitude, so it contributes little to a whole-brain estimate dominated by widespread aging-related change. Hippocampal and striatal atrophy, by contrast, produce changes that resemble normal aging and so register as elevated brain age. This interpretation agrees with earlier brain age studies in ALS. Hermann et al. [25] found no increase in PAD at the group level, but elevated PAD in patients with cognitive or behavioural impairment, and no effect of motor phenotype. Fang et al. [26] and, in a small longitudinal sample, Mohammadi et al. [27] linked accelerated brain aging in ALS to cognitive impairment and executive dysfunction, respectively.

The association with nucleus accumbens volume is also relevant. The accumbens is a ventral striatal structure central to motivation. Apathy is the most common behavioural change in ALS [47], and accumbens volume correlates with apathy severity in ALS [48].

PAD was also associated with reduced volume in all five callosal segments, most strongly the central segment (*r* = *−*0.40). Callosal involvement reflects degeneration of interhemispheric connections and is a consistent feature of ALS. It is independent of clinical upper motor neuron signs, and includes tracts connecting the central callosum with primary motor and premotor cortex [49]. Involvement of the callosal body has been reported in ALS regardless of *C9orf72* genotype [46]. The callosal association may therefore be the component of PAD most closely related to motor system pathology. Its prominence may reflect the fact that the corpus callosum also thins with normal aging.

The ventricular correlations most likely reflect secondary, ex vacuo enlargement following loss of surrounding grey and white matter. This finding is non-specific, but ventricular enlargement is among the most strongly age-related structural changes. In line with this, ventricular and periventricular regions were among those most consistently attended to by the network (Fig 5).

### Heterogeneity in ALS

PAD varied widely among patients with ALS (SD = 7.29 years before and 7.11 years after adjustment for age and sex), with some showing markedly elevated brain age and others predicted ages well below their chronological age (Fig 4). This spread was comparable to that of healthy controls (SD = 7.10 and 7.00 years), so variability in ALS cannot by itself be attributed to disease heterogeneity, and measurement variability, including variability arising from site and scanner differences, likely contributes. Nevertheless, previous work has shown that PAD in ALS varies with clinical phenotype, being elevated in patients with cognitive or behavioural impairment and lower than in controls among cognitively normal patients [25]. In our cohort, smaller cerebellar cortical volume was associated with higher PAD (*r* = *−*0.21 to *−*0.23), and increased cerebellar volume has been identified as a potential resilience factor in cognitively normal patients with ALS [25].

Several biological factors could contribute to elevated PAD in a subset of patients. One possibility is cognitive and behavioural impairment. ALS is clinically and pathologically heterogeneous and these deficits affect more than half of patients [23]. Another factor could be the *C9orf72* hexanucleotide expansion.

Carriers show more extensive extra-motor involvement, including frontotemporal and thalamic regions [46]. They follow the same pTDP-43 staging sequence as non-carriers but with a greater regional burden of pathology [22]. Furthermore, age-related co-pathology could also contribute to this. Patients with ALS are, on average, older adults and conditions such as cerebral small vessel disease or AD-type changes could raise PAD independently of ALS. Together, these considerations suggest that PAD may be more useful for identifying patients with greater extra-motor or multisystem involvement than as a marker of ALS itself.

### Clinical correlations in ALS

PAD in ALS was not associated with ALSFRS-R, disease progression rate, or symptom duration. This should not be read simply as a failure of the biomarker. ALSFRS-R reflects functional loss from combined upper and lower motor neuron involvement, much of which (particularly lower motor neuron and spinal involvement) cerebral MRI does not capture. In our results, given that PAD appears to index extra-motor rather than motor involvement, a lack of association with ALSFRS-R and progression rate is unsurprising and it agrees with the absence of motor effects on PAD reported previously [25].

Conversely, higher PAD was weakly associated with lower ECAS total score (*r* = *−*0.18). This fits the interpretation that PAD indexes extra-motor involvement, and agrees with previous reports linking brain age in ALS to cognitive and behavioural impairment [25, 26] and executive dysfunction [27]. The association was small and only marginally significant (*p*_FDR_ = 0.048), which may reflect that ECAS total is a screening score and that impairment is concentrated in a subset of patients. Elevated PAD has previously been found specifically in patients classified as cognitively or behaviourally impaired [25]. Comparisons by ALS-specific and ALS-non-specific ECAS domains, or by ALS–FTD classification [23], would test this more directly.

The cross-sectional design also prevents us from assessing whether PAD predicts later clinical decline. Previous findings suggest that brain age carries prognostic information in ALS and that older brain age has been associated with shorter survival [26], while younger brain age has been linked with longer survival [25].

### Model attention

The group-average Grad-CAM maps for AD and ALS were broadly similar, differing mainly in the intensity and lateralization of attention (Fig 5). In both groups, attention was greatest in frontal and periventricular regions surrounding the frontal horns of the lateral ventricles, with additional attention in inferior temporal regions. Neither the motor strip nor the parietal cortex was a prominent focus. This similarity between groups is expected given how the model was trained. Grad-CAM shows the features used to predict age, and a model trained only on healthy controls learns a fixed set of aging-sensitive regions regardless of the diagnosis of the person being scanned. Disease-specific pathology therefore influences PAD only to the extent that it changes these aging-relevant features. This helps explain both the sensitivity of PAD to AD and its limited sensitivity to the motor-predominant pathology of ALS. It also suggests that the regional correlations reported above describe which disease-related changes coincide with higher PAD, not which regions the model uses directly. Ventricular enlargement, which was prominent in the attention maps, was among the strongest regional correlates of PAD in both diseases. In contrast, the parietal regions associated with PAD in AD and the deep grey matter structures associated with PAD in ALS were not prominent foci of attention, suggesting that disease-related changes in these regions affect PAD partly through their downstream effects on aging-sensitive features. Because the maps come from the final encoder layer, their spatial resolution is coarse, and focal attention patterns may not be resolved.

### Clinical implications

Taken together, our findings suggest that brain age is most informative where disease overlaps with the cerebral architecture of normal aging. In AD, PAD gives a single summary measure that tracks temporoparietal and medial temporal atrophy along with cognitive and clinical severity. In ALS, global PAD is not suitable as a diagnostic marker, but it may still be useful to aid in the identification of patients with subcortical and extra-motor involvement and thus has the potential to inform patient stratification in clinical trials. However, PAD is unlikely to be useful as a standalone measure. Instead, the normative comparison it provides may complement localized neuroimaging features, genetic factors, biofluid markers, and clinical scales within broader prognostic and monitoring models. Of course, before this is suitable for such work, rigorous independent validation in external ALS cohorts is required.

### Limitations and future work

Our work is not without limitations and there are several that should be considered. First, the design is cross-sectional. Interpretations of PAD in terms of disease stage or spread are inferences from differences between subjects, not true observations of progression. The neuropathological stages on which part of our interpretation rests are themselves derived from cross-sectional autopsy data. Future work should examine longitudinal imaging measures which would help elucidate whether PAD increases with disease progression and predicts survival or functional decline. Second, site effects could not be accounted for. Each disease cohort came from a single consortium (AD from ADNI, ALS from CALSNIC), so differences between disease groups are partly confounded with differences in acquisition. Despite having a harmonized multicentre data collection protocol within CALSNIC, site remains a source of variability since the data were collected across multiple sites. Training on healthy controls pooled across many sites and scanners was intended to reduce the model’s sensitivity to site-specific noise, as site-specific confounds commonly cause deep learning models to overfit [16], but this does not remove site effects from the disease comparisons. Future work should apply harmonization methods such as ComBat [50] or residualization [51] and compare each disease group with controls from the same sites. Third, because DLBS contributed repeated scans and the original data split was performed at the scan level, some participants had scans in both the training or validation sets and the test set. Test-set evaluation was therefore restricted to participants with no scans in the training or validation sets, which reduced the healthy control comparison group to 81 scans from 80 participants and limited statistical power for group comparisons, particularly for the small effect in ALS. Fourth, although regional associations were adjusted for age and sex (and, for volumes, intracranial volume), and clinical associations for age and sex, the weaker clinical associations, particularly with ECAS and CDR-SB, were only marginally significant and should be interpreted as exploratory. Fifth, we lacked molecular confirmation of pathology in AD (amyloid and tau status). In ALS, we lacked *C9orf72* genotyping and formal cognitive–behavioural classification according to ALS–FTD criteria [23]. This limits our ability to attribute variation in PAD to specific biological subtypes. Sixth, T1w imaging measures macroscopic volume and thickness and is relatively insensitive to early microstructural degeneration. Diffusion-weighted imaging of the corticospinal tracts, a hallmark of ALS pathology [52], and of callosal motor fibres could capture motor system involvement that a T1w-based brain age model cannot. Finally, a single global brain age estimate cannot show which regions drive an individual’s PAD, and Grad-CAM gives only a coarse, group-level view of model attention. Regional or voxel-wise brain age approaches [17] may preserve the spatial specificity that a global estimate loses, and may be better suited to focal, system-specific disorders such as ALS.

## Conclusion

This study presents a dual-task autoencoder for brain age prediction that combines image reconstruction with age regression and achieves accuracy approaching that of a state-of-the-art model trained on the same data. Applied to AD and ALS, the resulting PAD biomarker revealed a clear contrast between the two diseases. In AD, PAD was substantially elevated and was associated with ventricular enlargement, widespread cortical atrophy centered on temporoparietal cortex and extending to medial temporal regions, and clinical severity. In ALS, PAD was not significantly elevated at the group level but was associated with subcortical and extra-motor structures rather than the motor cortex, with a weak association with cognitive scores and none with functional status, progression rate, or symptom duration in our cohort. Therefore, in ALS, PAD is unlikely to serve as a diagnostic marker but may help characterize subcortical and extra-motor involvement and stratify patients, alongside disease-specific imaging, clinical, and biofluid measures. Together, our findings suggest that the sensitivity of PAD depends on how closely a disease’s pathology overlaps with the structural changes of normal aging.

## Supporting information

**S1 Table. Regional associations with PAD in AD.** Partial correlations adjusted for age and sex, and additionally for eTIV for volumes. All 58 significant features are shown.

**S2 Table. Regional associations with PAD in ALS.** Partial correlations adjusted for age and sex, and additionally for eTIV for volumes. All 39 significant features are shown.

## Data Availability

The CALSNIC data that underpins this study cannot be shared publicly because of ethical and legal restrictions. CALSNIC participants consented to the use of their data within the CALSNIC research program only, not to open public release. De-identified data are available to qualified researchers on reasonable request, subject to a data sharing agreement and approval from the relevant ethics boards. Requests can be sent to the CALSNIC data access committee, as well as to the corresponding author.

## Acknowledgments

The authors acknowledge the time and effort of all the CALSNIC [30] participants and their caregivers to make this work possible. The authors recognize and express gratitude for the work of the research staff, which includes study coordinators, research assistants, and MRI technicians as well as the respective principal investigators at each CALSNIC research site. The members of the CALSNIC group contributed to the data acquisition. The authors are grateful to the study participants, site principal investigators, research staff, and MRI technologists.

## CALSNIC site principal investigators

Sanjay Kalra (University of Alberta, Edmonton), Christopher Hanstock (University of Alberta, Edmonton), Alan Wilman (University of Alberta, Edmonton), Dean Eurich (University of Alberta, Edmonton), Christian Beaulieu (University of Alberta, Edmonton), Yee Hong Yang (University of Alberta, Edmonton), Lawrence Korngut (University of Calgary, Calgary), Richard Frayne (University of Calgary, Calgary), Hannah Briemberg (University of British Columbia, Vancouver), Lorne Zinman (University of Toronto, Toronto), Agessandro Abrahao (University of Toronto, Toronto), Simon Graham (University of Toronto, Toronto), Angela Genge (McGill University, Montreal), Annie Dionne (Université Laval, Quebec City), Nicolas Dupré (Université Laval, Quebec City), Christen Shoesmith (Western University, London), Michael Benatar (University of Miami, Miami), Robert Welsh (University of Utah, Salt Lake City).

## Notes

### Competing Interest Statement

The authors have declared no competing interest.

### Clinical Trial

NCT02405182

### Author Declarations

All CALSNIC study participants provided written informed consent and the study was authorized by the local research ethics review board at each site in accordance with the ethical standards laid down in the 1964 Declaration of Helsinki and its later amendments. CALSNIC is registered with ClinicalTrials.gov as NCT02405182 and NCT03362658 on April 1, 2015, and December 5, 2017, respectively. ADNI, IXI, and DLBS are publicly available datasets collected with participants’ informed consent under the ethical approvals of their respective institutions. The study was approved by the Health Research Ethics Board-Health Panel (Research Ethics Board (REB) 3) at the University of Alberta

## References

1. Vos T, Flaxman AD, Naghavi M, Lozano R, Michaud C, Ezzati M, et al. Years lived with disability (YLDs) for 1160 sequelae of 289 diseases and injuries 1990–2010: a systematic analysis for the Global Burden of Disease Study 2010. The lancet. 2012;380(9859):2163–96.

2. Cole JH, Franke K. Predicting Age Using Neuroimaging: Innovative Brain Ageing Biomarkers. Trends in Neurosciences. 2017 Dec;40(12):681–90. Available from: https://linkinghub.elsevier.com/retrieve/pii/S016622361730187X. doi:10.1016/j.tins.2017.10.001.

3. Dinsdale NK, Bluemke E, Smith SM, Arya Z, Vidaurre D, Jenkinson M, et al. Learning patterns of the ageing brain in MRI using deep convolutional networks. NeuroImage. 2021 Jan;224:117401. Available from: https://linkinghub.elsevier.com/retrieve/pii/S1053811920308867. doi:10.1016/j.neuroimage.2020.117401.

4. Franke K, Gaser C. Longitudinal Changes in Individual *BrainAGE* in Healthy Aging, Mild Cognitive Impairment, and Alzheimer’s Disease. GeroPsych. 2012 Jan;25(4):235–45. Available from: https://econtent.hogrefe.com/doi/10.1024/1662-9647/a000074. doi:10.1024/1662-9647/a000074.

5. Leonardsen EH, Peng H, Kaufmann T, Agartz I, Andreassen OA, Celius EG, et al. Deep neural networks learn general and clinically relevant representations of the ageing brain. NeuroImage. 2022 Aug;256:119210. Available from: https://linkinghub.elsevier.com/retrieve/pii/S1053811922003342. doi:10.1016/j.neuroimage.2022.119210.

6. Kaufmann T, van der Meer D, Doan NT, Schwarz E, Lund MJ, Agartz I, et al. Common brain disorders are associated with heritable patterns of apparent aging of the brain. Nature Neuroscience. 2019 Oct;22(10):1617–23. Available from: https://www.nature.com/articles/s41593-019-0471-7. doi:10.1038/s41593-019-0471-7.

7. Cole JH, Ritchie SJ, Bastin ME, Valdés Hernández MC, Muñoz Maniega S, Royle N, et al. Brain age predicts mortality. Molecular Psychiatry. 2018 May;23(5):1385–92. Available from: https://www.nature.com/articles/mp201762. doi:10.1038/mp.2017.62.

8. Franke K, Ziegler G, Klöppel S, Gaser C. Estimating the age of healthy subjects from T1-weighted MRI scans using kernel methods: Exploring the influence of various parameters. NeuroImage. 2010 Apr;50(3):883–92. Available from: https://linkinghub.elsevier.com/retrieve/pii/S1053811910000108. doi:10.1016/j.neuroimage.2010.01.005.

9. Beheshti I, Maikusa N, Matsuda H. The accuracy of T1-weighted voxel-wise and region-wise metrics for brain age estimation. Computer Methods and Programs in Biomedicine. 2022 Feb;214:106585. Available from: https://linkinghub.elsevier.com/retrieve/pii/S0169260721006593. doi:10.1016/j.cmpb.2021.106585.

10. Plis SM, Hjelm DR, Salakhutdinov R, Allen EA, Bockholt HJ, Long JD, et al. Deep learning for neuroimaging: a validation study. Frontiers in neuroscience. 2014;8:229.

11. Cole JH, Poudel RPK, Tsagkrasoulis D, Caan MWA, Steves C, Spector TD, et al. Predicting brain age with deep learning from raw imaging data results in a reliable and heritable biomarker. NeuroImage. 2017 Dec;163:115–24. Available from: https://linkinghub.elsevier.com/retrieve/pii/S1053811917306407. doi:10.1016/j.neuroimage.2017.07.059.

12. Bycroft C, Freeman C, Petkova D, Band G, Elliott LT, Sharp K, et al. The UK Biobank resource with deep phenotyping and genomic data. Nature. 2018;562(7726):203–9.

13. Peng H, Gong W, Beckmann CF, Vedaldi A, Smith SM. Accurate brain age prediction with lightweight deep neural networks. Medical Image Analysis. 2021 Feb;68:101871. Available from: https://linkinghub.elsevier.com/retrieve/pii/S1361841520302358. doi:10.1016/j.media.2020.101871.

14. Jonsson BA, Bjornsdottir G, Thorgeirsson TE, Ellingsen LM, Walters GB, Gudbjartsson DF, et al. Brain age prediction using deep learning uncovers associated sequence variants. Nature Communications. 2019 Nov;10(1):5409. Available from: https://www.nature.com/articles/s41467-019-13163-9. doi:10.1038/s41467-019-13163-9.

15. Pinaya WHL, Tudosiu PD, Gray R, Rees G, Nachev P, Ourselin S, et al. Unsupervised brain imaging 3D anomaly detection and segmentation with transformers. Medical Image Analysis. 2022 Jul;79:102475. Available from: https://linkinghub.elsevier.com/retrieve/pii/S1361841522001220. doi:10.1016/j.media.2022.102475.

16. Barbano CA, Dufumier B, Duchesnay E, Grangetto M, Gori P. Robust brain age estimation from structural MRI with contrastive learning. Pattern Recognition Letters. 2026;203:78–84. doi:10.1016/j.patrec.2026.02.032.

17. Popescu SG, Glocker B, Sharp DJ, Cole JH. Local Brain-Age: A U-Net Model. Frontiers in Aging Neuroscience. 2021 Dec;13:761954. Available from: https://www.frontiersin.org/articles/10.3389/fnagi.2021.761954/full. doi:10.3389/fnagi.2021.761954.

18. Kanwal M, Son Y. Deeply Supervised Multi-Task Autoencoder for Biological Brain Age estimation using three dimensional T_1_-weighted magnetic resonance imaging; 2025. Available from: https://arxiv.org/abs/2508.01565. arXiv:2508.01565.

19. Juglan R, Ligero M, Carrero ZI, Rabasco A, Lenz T, Misera L, et al.. Three-dimensional end-to-end deep learning for brain MRI analysis; 2025. Available from: https://arxiv.org/abs/2506.23916. arXiv:2506.23916.

20. Dickerson BC, Bakkour A, Salat DH, Feczko E, Pacheco J, Greve DN, et al. The cortical signature of Alzheimer’s disease: regionally specific cortical thinning relates to symptom severity in very mild to mild AD dementia and is detectable in asymptomatic amyloid-positive individuals. Cerebral cortex. 2009;19(3):497–510. doi:10.1093/cercor/bhn113.

21. Douaud G, Groves AR, Tamnes CK, Westlye LT, Duff EP, Engvig A, et al. A common brain network links development, aging, and vulnerability to disease. Proceedings of the National Academy of Sciences. 2014;111(49):17648–53. doi:10.1073/pnas.1410378111.

22. Brettschneider J, Del Tredici K, Toledo JB, Robinson JL, Irwin DJ, Grossman M, et al. Stages of pTDP-43 pathology in amyotrophic lateral sclerosis. Annals of Neurology. 2013;74(1):20–38. doi:10.1002/ana.23937.

23. Strong MJ, Abrahams S, Goldstein LH, Woolley S, McLaughlin P, Snowden J, et al. Amyotrophic lateral sclerosis - frontotemporal spectrum disorder (ALS-FTSD): revised diagnostic criteria. Amyotrophic Lateral Sclerosis and Frontotemporal Degeneration. 2017;18(3–4):153–74. doi:10.1080/21678421.2016.1267768.

24. Richards D, Morren JA, Pioro EP. Time to diagnosis and factors affecting diagnostic delay in amyotrophic lateral sclerosis. Journal of the Neurological Sciences. 2020;417:117054. doi:10.1016/j.jns.2020.117054.

25. Hermann A, Tarakdjian GN, Temp AGM, Kasper E, Machts J, Kaufmann J, et al. Cognitive and behavioural but not motor impairment increases brain age in amyotrophic lateral sclerosis. Brain Communications. 2022 Sep;4(5):fcac239. Available from: https://academic.oup.com/braincomms/article/doi/10.1093/braincomms/fcac239/6711574. doi:10.1093/braincomms/fcac239.

26. Fang C, Jin J, Shi W, Xu X, Li H, Duan Q, et al. Accelerated brain aging in amyotrophic lateral sclerosis and its prognostic associations: a cohort study. BMC Medicine. 2026 Jan;24:86. doi:10.1186/s12916-026-04631-3.

27. Mohammadi S, Ghaderi S, Fatehi F, Kalra S, Batouli SAH. Pathological aging of patients with amyotrophic lateral sclerosis: a preliminary longitudinal study. Brain and Behavior. 2025;15(5):e70484. doi:10.1002/brb3.70484.

28. He K, Zhang X, Ren S, Sun J. Deep residual learning for image recognition. In: Proceedings of the IEEE conference on computer vision and pattern recognition; 2016. p. 770–8.

29. Weiner MW, Veitch DP, Aisen PS, Beckett LA, Cairns NJ, Green RC, et al. The Alzheimer’s Disease Neuroimaging Initiative: a review of papers published since its inception. Alzheimer’s & Dementia. 2013;9(5):e111–94.

30. Kalra S, Khan M, Barlow L, Beaulieu C, Benatar M, Briemberg H, et al. The Canadian ALS Neuroimaging Consortium (CALSNIC)-a multicentre platform for standardized imaging and clinical studies in ALS. MedRxiv. 2020:2020–07.

31. Park DC, Hennessee JP, Smith ET, Chan MY, Chen X, Dakanali M, et al. The dallas lifespan brain study: A comprehensive adult lifespan data set of brain and cognitive aging. Scientific Data. 2025;12(1):846.

32. Information eXtraction from Images (IXI) Dataset;. Available from: https://brain-development.org/ixi-dataset/.

33. Fischl B. FreeSurfer. Neuroimage. 2012;62(2):774–81.

34. Jenkinson M, Beckmann CF, Behrens TE, Woolrich MW, Smith SM. Fsl. Neuroimage. 2012;62(2):782–90.

35. Rajabli R, Soltaninejad M, Fonov VS, Bzdok D, Collins DL. Brain Age Prediction: Deep Models Need a Hand to Generalize. Human Brain Mapping. 2025 Aug;46(11):e70254. Available from: https://onlinelibrary.wiley.com/doi/10.1002/hbm.70254. doi:10.1002/hbm.70254.

36. Selvaraju RR, Cogswell M, Das A, Vedantam R, Parikh D, Batra D. Grad-cam: Visual explanations from deep networks via gradient-based localization. In: Proceedings of the IEEE international conference on computer vision; 2017. p. 618–26.

37. Gildenblat J. pytorch-grad-cam; 2020. https://github.com/jacobgil/pytorch-grad-cam.

38. Bashyam VM, Erus G, Doshi J, Habes M, Nasrallah IM, Truelove-Hill M, et al. MRI signatures of brain age and disease over the lifespan based on a deep brain network and 14 468 individuals worldwide. Brain. 2020;143(7):2312–24.

39. Buckner RL, Snyder AZ, Shannon BJ, LaRossa G, Sachs R, Fotenos AF, et al. Molecular, structural, and functional characterization of Alzheimer’s disease: evidence for a relationship between default activity, amyloid, and memory. The Journal of Neuroscience. 2005;25(34):7709–17. doi:10.1523/JNEUROSCI.2177-05.2005.

40. Frisoni GB, Fox NC, Jack Jr CR, Scheltens P, Thompson PM. The clinical use of structural MRI in Alzheimer disease. Nature reviews neurology. 2010;6(2):67–77.

41. Liem F, Varoquaux G, Kynast J, Beyer F, Masouleh SK, Huntenburg JM, et al. Predicting brain-age from multimodal imaging data captures cognitive impairment. Neuroimage. 2017;148:179–88.

42. Bede P, Elamin M, Byrne S, McLaughlin RL, Kenna K, Vajda A, et al. Basal ganglia involvement in amyotrophic lateral sclerosis. Neurology. 2013;81(24):2107–15.

43. Christidi F, Karavasilis E, Velonakis G, Ferentinos P, Rentzos M, Kelekis N, et al. The clinical and radiological spectrum of hippocampal pathology in amyotrophic lateral sclerosis. Frontiers in neurology. 2018;9:523.

44. Kassubek J, Müller HP, Del Tredici K, Brettschneider J, Pinkhardt EH, Lulé D, et al. Diffusion tensor imaging analysis of sequential spreading of disease in amyotrophic lateral sclerosis confirms patterns of TDP-43 pathology. Brain. 2014;137(6):1733–40. doi:10.1093/brain/awu090.

45. Chipika RH, Finegan E, Li Hi Shing S, McKenna MC, Christidi F, Chang KM, et al. “Switchboard” malfunction in motor neuron diseases: selective pathology of thalamic nuclei in amyotrophic lateral sclerosis and primary lateral sclerosis NeuroImage: Clinical. 2020;27:102300. doi:10.1016/j.nicl.2020.102300.

46. Bede P, Bokde ALW, Byrne S, Elamin M, McLaughlin RL, Kenna K, et al. Multiparametric MRI study of ALS stratified for the C9orf72 genotype. Neurology. 2013;81(4):361–9. doi:10.1212/WNL.0b013e31829c5eee.

47. Lillo P, Mioshi E, Zoing MC, Kiernan MC, Hodges JR. How common are behavioural changes in amyotrophic lateral sclerosis? Amyotrophic Lateral Sclerosis. 2011;12(1):45–51. doi:10.3109/17482968.2010.520718.

48. Machts J, Loewe K, Kaufmann J, Jakubiczka S, Abdulla S, Petri S, et al. Basal ganglia pathology in ALS is associated with neuropsychological deficits. Neurology. 2015;85(15):1301–9. doi:10.1212/WNL.0000000000002017.

49. Filippini N, Douaud G, Mackay C, Knight S, Talbot K, Turner M. Corpus callosum involvement is a consistent feature of amyotrophic lateral sclerosis. Neurology. 2010;75(18):1645–52. doi:10.1212/WNL.0b013e3181fb84d1.

50. Fortin JP, Parker D, Tunç B, Watanabe T, Elliott MA, Ruparel K, et al. Harmonization of multi-site diffusion tensor imaging data. Neuroimage. 2017;161:149–70.

51. Dukart J, Schroeter ML, Mueller K, Initiative ADN. Age correction in dementia–matching to a healthy brain. PloS one. 2011;6(7):e22193.

52. Toosy A, Werring D, Orrell R, Howard R, King M, Barker G, et al. Diffusion tensor imaging detects corticospinal tract involvement at multiple levels in amyotrophic lateral sclerosis. Journal of Neurology, Neurosurgery & Psychiatry. 2003;74(9):1250–7.

